# Felt rather than seen: Aesthetic dissatisfaction tracks symptom burden more closely than body size in lipedema. A longitudinal study of 1,300 women

**DOI:** 10.64898/2026.11.30.26369312

**Authors:** Alexandre Campos Moraes Amato, Juliana Lelis Spirandeli Amato, Daniel Augusto Benitti

## Abstract

Women with lipedema, a chronic disorder of leg fat, are often intensely dissatisfied with their appearance, and clinicians sometimes read this as body dysmorphic disorder. In 1,300 Brazilian women with 4,081 repeated questionnaire assessments, we tested whether dissatisfaction follows the felt body (symptom burden) or the measured body (weight, body mass index, leg volume). Within women over time, between women, and at first visit, aesthetic dissatisfaction tracked symptoms, especially heaviness, fatigue, tenderness and swelling, more closely than body size. We propose interoceptive dysmorphia as a model and argue that clinicians should respond to dissatisfaction with symptom care before psychiatric labeling.

---

Women with lipedema live in bodies that hurt, swell and feel heavy, and many of them are also deeply dissatisfied with how their legs look. In clinical practice across several countries, that dissatisfaction is sometimes read as a distortion of body image, or body dysmorphic disorder. In this article we report what we learned when we followed 1,300 Brazilian women with lipedema over repeated visits and asked whether their aesthetic dissatisfaction moved with how their bodies felt or with how large their bodies were. We intend a theoretical contribution, a model we call interoceptive dysmorphia, in which dissatisfaction with appearance is anchored in aversive bodily sensations rather than in distorted perception, and a practice contribution: we argue that clinicians who meet intense dissatisfaction should assess and treat symptoms before considering any psychiatric label. Although we studied women at one center in Brazil, the questions we asked apply wherever women with chronic, visible and frequently dismissed bodily conditions seek care, and we offer the study for replication elsewhere.

## Background

Lipedema is a chronic disorder of subcutaneous adipose tissue that affects almost exclusively women and causes symmetrical, disproportionate enlargement of the legs, and often the arms, sparing the feet and hands (Buck & Herbst, 2016; Herbst et al., 2021; Wold et al., 1951). In an online survey, Amato et al. (2022) estimated a prevalence of 12.3% among Brazilian women, and clinicians frequently confuse the disease with obesity and lymphedema (Buck & Herbst, 2016). Women describe a cluster of bodily sensations in the affected limbs: heaviness, tension, tenderness to touch, easy bruising, swelling, fatigue and, in many but not all, spontaneous pain (Aday et al., 2024; Al-Ghadban et al., 2025; Herbst et al., 2021). Researchers have found increased macrophages and dilated microvessels in the tissue (Al-Ghadban et al., 2019), and sensory testing has led investigators to describe peripheral sensitization and neurogenic inflammation (Chakraborty et al., 2022; Dinnendahl et al., 2024).

Investigators in Sweden, Poland, Germany and Italy have documented the psychological burden of the disease. Health-related quality of life in women with lipedema is lower than in healthy controls across all domains, comparable in several to that of women with advanced cancer (Goodrose-Flores & Björkhem-Bergman, 2026), and impaired in several countries (Dudek et al., 2021; Dudek et al., 2016; Hamatschek et al., 2022). Body image concern is higher than in controls (Fabbro et al., 2026; Goodrose-Flores & Björkhem-Bergman, 2026). Because these women are often intensely dissatisfied with limbs that others may see as only moderately enlarged, clinicians sometimes frame the dissatisfaction as body dysmorphic disorder (BDD), a condition defined by preoccupation with a perceived defect that is not observable or appears slight to others (American Psychiatric Association, 2022).

That framing assumes that dissatisfaction is a judgment about how the body looks. In lipedema, however, women also persistently feel their bodies: the affected limbs send aversive signals of heaviness, pressure and tenderness throughout the day. Interoception, the sensing and interpretation of signals from within the body, shapes the experience of the bodily self, emotion and mental health (Khalsa et al., 2018; Tsakiris & Critchley, 2016). In experimental work, researchers have related interoceptive accuracy to body dysmorphic symptoms (Kunstman et al., 2016); others have documented disturbances of the bodily self, including interoceptive dysfunction, in fibromyalgia (Mesce et al., 2026); and altered interoceptive processing has been proposed as a contributor to body image disturbance across clinical populations (Choquette & Khalsa, 2025). In lipedema itself the evidence is scarce: in a small study of 26 people with lymphedema or lipedema (12 with lipedema), investigators found that body image was not related to body mass index and that, after manual lymphatic drainage, its change correlated with the reduction in limb circumference (Ersoy et al., 2025).

Social experience may matter as well. In qualitative work published in *Health Care for Women International*, women with lipedema described healthcare encounters in which their symptoms were doubted and weight loss was prescribed (Melander et al., 2022), and Swedish women with lipedema reported health-related stigma well above that of the general female population (Falck et al., 2025). Philosophers have called this kind of experience epistemic injustice, in which the testimony of ill people about their own bodies is given less credibility than it deserves (Carel & Kidd, 2014).

We therefore propose a working model, interoceptive dysmorphia: dissatisfaction with appearance that is anchored in aversive bodily sensations rather than in a distorted visual representation of the body. We treat the model as a hypothesis, not a diagnosis, and we derived three testable predictions from it. Within the same woman, aesthetic dissatisfaction should rise and fall with symptom burden more closely than with weight or limb volume; between women, it should be related more strongly to symptom burden than to body size; and the symptoms most closely tied to aesthetic change should be those that describe how the limb feels (heaviness, tension, tenderness) rather than those unrelated to its size and texture. We tested these predictions in 1,300 women assessed repeatedly with the same instrument.

## Methods

### Epistemological approach and design

We worked within a post-positivist, quantitative tradition. We treated questionnaire scores as imperfect but meaningful measures of women’s own reports of their bodily experience, and we tested predictions derived from the model rather than generating theory from the data. We conducted a retrospective cohort study with routinely collected data from a single tertiary vascular surgery center in São Paulo, Brazil, and we report it following the Strengthening the Reporting of Observational Studies in Epidemiology (STROBE) statement (von Elm et al., 2007). The order in which individual symptoms resolve in this cohort has been reported previously (Amato et al., 2026); the aesthetic item and body measurements analyzed here were not part of that report.

### Ethics and consent

The Research Ethics Committee of Hospital IGESP (São Paulo, Brazil) reviewed and approved the study (CAAE 94620125.0.0000.5450; opinion 8.163.019, approved 10 February 2026). We conducted the study in accordance with the Declaration of Helsinki. Informed consent to participate was not obtained from individual participants: because we used retrospective data collected during routine care, the committee waived the requirement for informed consent. Names and e-mail addresses were used only to link records and were removed before analysis. We were not blinded when we formulated the hypothesis or selected the variables, which were fixed by the questionnaire; to limit analytic flexibility, we designated one primary analysis and report every definition of change.

### Participants and diagnosis

A vascular surgeon diagnosed lipedema clinically according to the Brazilian consensus statement (Amato et al., 2025). We recorded pain but did not require it for the diagnosis, unlike the authors of the German S2k guideline, who define lipedema as a painful disorder (Faerber et al., 2024). Pain was absent in 60% of the women in the original description of the disease (Wold et al., 1951), the authors of the United States standard of care do not treat it as an absolute criterion (Herbst et al., 2021), and pain is absent in 30% of women with stage 1 disease (Al-Ghadban et al., 2025) and in 9.7% of women who screened positive in a population survey (Amato et al., 2022); a pain-based definition would have excluded part of the population we set out to describe. All women who completed the questionnaire between May 2020 and December 2025 were eligible. Inclusion required a valid identifier, at least two assessments and at least 14 days between the first and last assessment. Sex was taken from the clinical record; lipedema occurs almost exclusively in women, and all research participants were women. Treatment was the conservative program routinely offered at the center, aimed at reducing symptom burden: graded compression, manual lymphatic drainage, supervised exercise and dietary guidance, in regimens that varied with clinical judgment and adherence. Protocols, doses and adherence were not recorded in a structured form and could not be analyzed (Amato et al., 2026). Assessments were requested at follow-up visits, without fixed intervals.

### Measures

The Lipedema Symptom Assessment Questionnaire (QuASiL) is a self-administered questionnaire adapted and validated for Brazilian women with lipedema (Amato, Amato, Benitti, & Amato, 2020; Amato, Amato, Benitti, & Dos Santos, 2020). Thirteen items rate symptoms on 0 to 10 numeric scales (Supplemental Table S1), and their sum is the symptom burden score (0 to 130). These items have been labeled inflammatory symptoms (Amato et al., 2026); here we use the neutral term symptom burden because no biological marker of inflammation was measured. Item 15 asks whether the woman is satisfied with the appearance of her legs, from 0 (very satisfied) to 10 (dissatisfied), and item 14 rates the impact on quality of life. Women reported their weight and height in each questionnaire; body mass index at baseline is the first available value. In participants who also had bioimpedance assessments, weight and lower-limb volume were measured on the center’s segmental bioimpedance device. We linked bioimpedance records to questionnaire records through the center’s contact register and the participant’s name. Change analyses with bioimpedance required one assessment within 30 days of the first questionnaire and another within 30 days of the last.

### Statistical analysis

We designated the mixed-model analysis below as primary; we treat p values from all other analyses as descriptive.

#### Primary analysis

We fitted linear mixed models with all visits, with aesthetic dissatisfaction as a function of symptom burden (per 10 points) and weight (per 10 kg), each split into a within-person component (visit value minus the woman’s mean) and a between-person component (the woman’s mean), adjusted for time since the first visit and age, with a random intercept and a random slope for time. The within-person coefficients address the main question, because each woman serves as her own control for stable traits such as body shape, personality and response style. To compare the two predictors on one scale, we also expressed both components per standard deviation (SD) and tested the difference between the standardized symptom and weight coefficients with a Wald test.

#### Secondary analyses

(1) For change from the first to the last visit, we computed Spearman correlations between change in aesthetic dissatisfaction and change in symptom burden, self-reported weight, measured weight and leg volume, and we compared correlations within the same women with the test of Meng, Rosenthal and Rubin for dependent correlations (Meng et al., 1992). (2) We regressed aesthetic change on symptom change and weight loss, adjusting for age, baseline body mass index, baseline symptom and aesthetic scores, log follow-up time and number of visits. (3) We analyzed the first visit of every woman with complete data, including those with a single visit.

#### Sensitivity and exploratory analyses

We recomputed change scores with a worst-early to best-late definition (highest score in the first half of visits and lowest in the second half), which may overstate change, and with the second visit as baseline, because symptom scores often rise at that visit. We repeated the bioimpedance analyses with stricter record linkage and without the 30-day window, and we assessed agreement between self-reported and measured weight in questionnaires completed within 30 days of a bioimpedance assessment. Item-level correlations (Bonferroni-corrected for 13 items), correlations by age and body mass index group (with Cochran’s Q for heterogeneity), and the number of women whose aesthetic score improved by 3 points or more without weight loss were exploratory; a 3-point threshold exceeds the 2-point or 30% change considered clinically important on 0 to 10 pain rating scales (Farrar et al., 2001). We compared included and excluded women to assess selection bias.

We handled missing data by available-case analysis and give the number analyzed for each estimate. We used Python 3.14.7 with pandas 3.1, SciPy 1.18 and statsmodels 0.15; the code is available on request. We considered a two-sided p < .05 significant.

## Results

### Participants

Of 3,206 women with at least one assessment, 1,856 had a single visit and 50 had less than 14 days of follow-up, leaving 1,300 research participants with 4,081 assessments (Figure 1). The median number of assessments was 2 (range, 2 to 18) and the median follow-up 181 days (interquartile range, 92 to 380). At the first visit, mean age was 44.2 years, mean body mass index 28.8 kg/m², symptom burden 66.5 of 130 and aesthetic dissatisfaction 8.0 of 10 (Table 1). Included women differed little from excluded women: they were slightly younger and had slightly higher body mass index and scores (standardized differences, 0.10 to 0.15; Supplemental Table S2).

**Figure 1.**
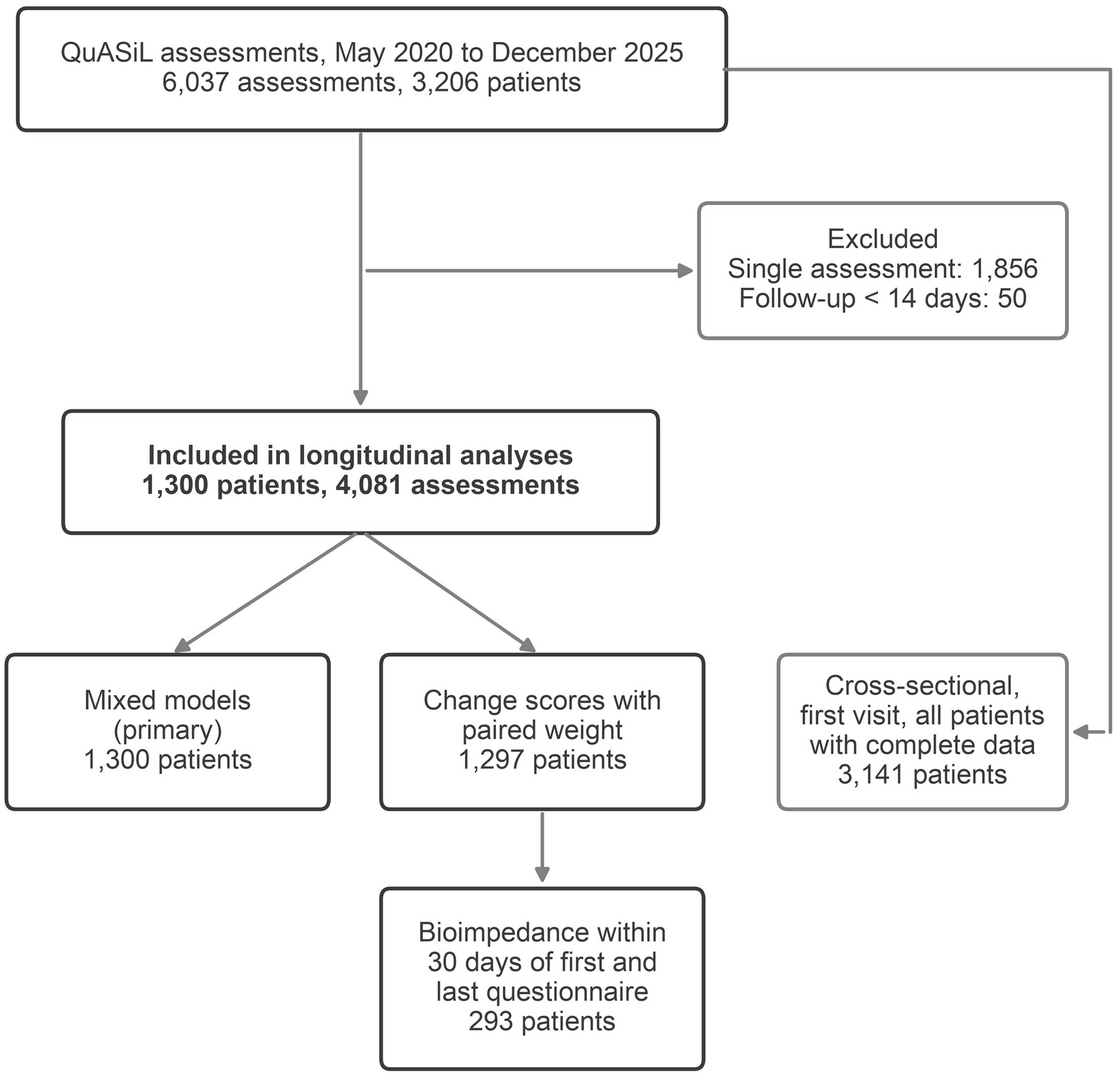
Flow of research participants, following the Strengthening the Reporting of Observational Studies in Epidemiology (STROBE) statement.

**Table 1.** Characteristics at the first visit.

| Characteristic | Included (n = 1,300) |
|---|---|
| Women, n (%) | 1,300 (100) |
| Age, years | 44.2 ± 12.3 |
| Weight, kg, first recorded (n = 1,297) | 77.4 ± 16.2 |
| Body mass index, kg/m<sup>2</sup>, first recorded (n = 1,279) | 28.8 ± 5.8 |
| Symptom burden, 0 to 130 | 66.5 ± 25.9 |
| Aesthetic dissatisfaction, 0 to 10 | 8.0 ± 3.1 |
| Quality of life impact, 0 to 10 | 5.7 ± 3.1 |
| Number of assessments, median (range) | 2 (2 to 18) |
| Follow-up, days, median (IQR) | 181 (92 to 380) |
| Bioimpedance within 30 days of first and last questionnaire, n (%) | 293 (22.5) |

Values are mean ± standard deviation unless stated otherwise. IQR = interquartile range.

### Change over follow-up

From the first to the last visit, symptom burden decreased by 9.3 points (95% confidence interval [CI], 7.9 to 10.6), aesthetic dissatisfaction by 0.65 points (95% CI, 0.46 to 0.85), and weight by 2.7 kg (95% CI, 2.3 to 3.1) (Supplemental Table S5).

### Within-person and between-person associations (primary analysis)

In the mixed model with symptoms and weight (1,300 women, 4,069 visits), aesthetic dissatisfaction rose by 0.29 points (95% CI, 0.24 to 0.35) for every 10-point within-person increase in symptom burden and by 0.64 points (95% CI, 0.45 to 0.84) for every 10-kg within-person increase in weight (Table 2; full model in Supplemental Table S3, part A). Because women’s weight varied much less than their symptoms (within-person SDs, 4.1 kg and 14.3 points), a typical within-person change in symptom burden was associated with a larger change in aesthetic dissatisfaction (0.42 points; 95% CI, 0.34 to 0.50) than a typical change in weight (0.26 points; 95% CI, 0.18 to 0.34); the difference was 0.16 points (95% CI, 0.03 to 0.28; p = .018). Between women, per SD, mean symptom burden was associated with 0.78 points (95% CI, 0.65 to 0.90) and mean weight with 0.15 points (95% CI, 0.03 to 0.27) of dissatisfaction (difference, p < .001).

**Table 2.**
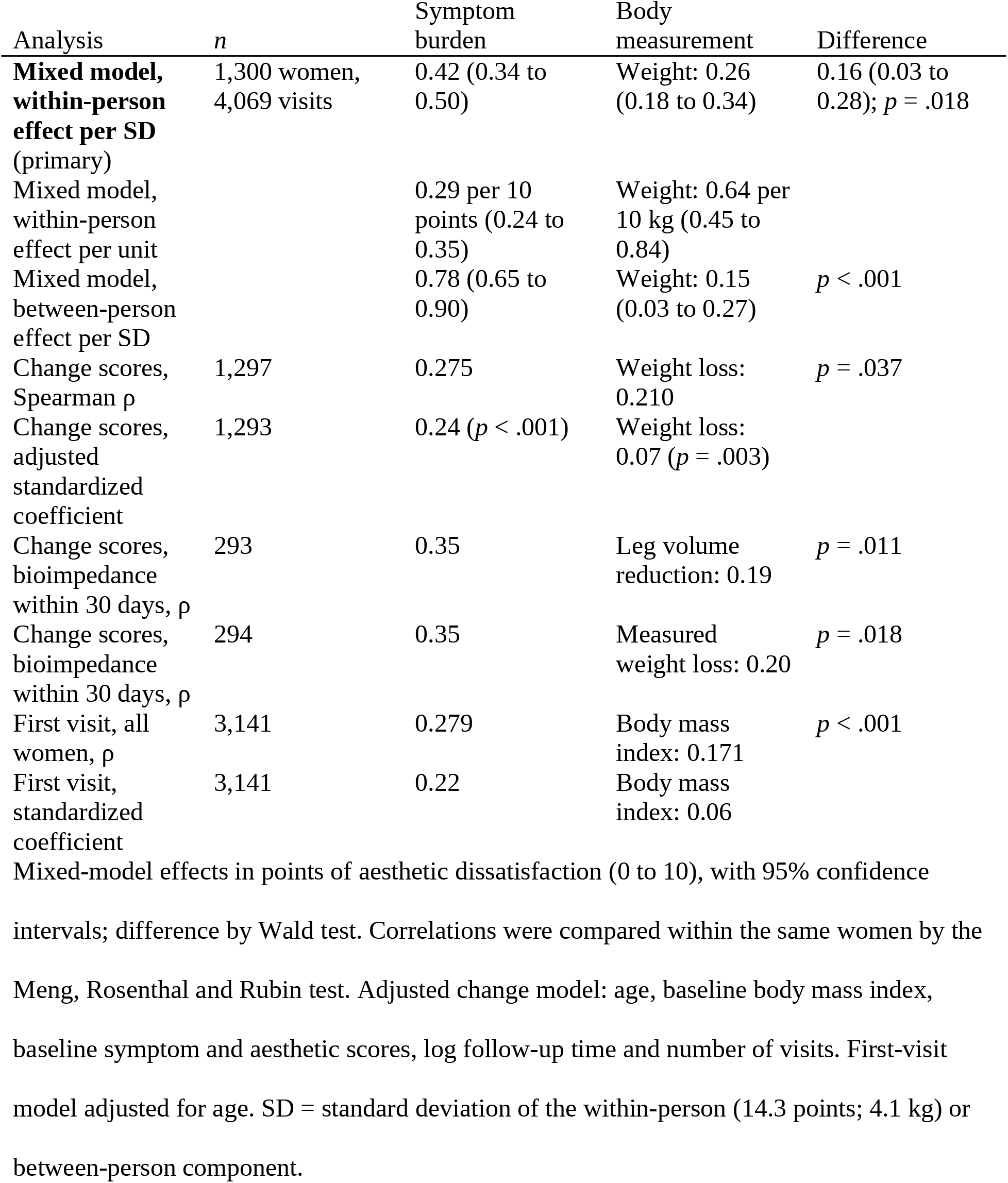
Symptom burden versus body measurements as correlates of aesthetic dissatisfaction.

### Change scores and adjusted models

In the 1,297 women with paired weight, change in symptom burden correlated more strongly with change in aesthetic dissatisfaction (ρ = 0.275) than weight loss did (ρ = 0.210; difference, p = .037; Figure 2). After adjustment, the standardized coefficient was 0.24 for symptom change and 0.07 for weight loss (Table 2); neither follow-up time (p = .98) nor number of visits (p = .91) was associated with aesthetic change. In the 293 women with bioimpedance within 30 days of their first and last questionnaires, symptom change (ρ = 0.35) correlated more strongly with aesthetic change than leg volume reduction did (ρ = 0.19; p = .011), and in 294 women more strongly than measured weight loss did (ρ = 0.35 vs 0.20; p = .018).

**Figure 2.**
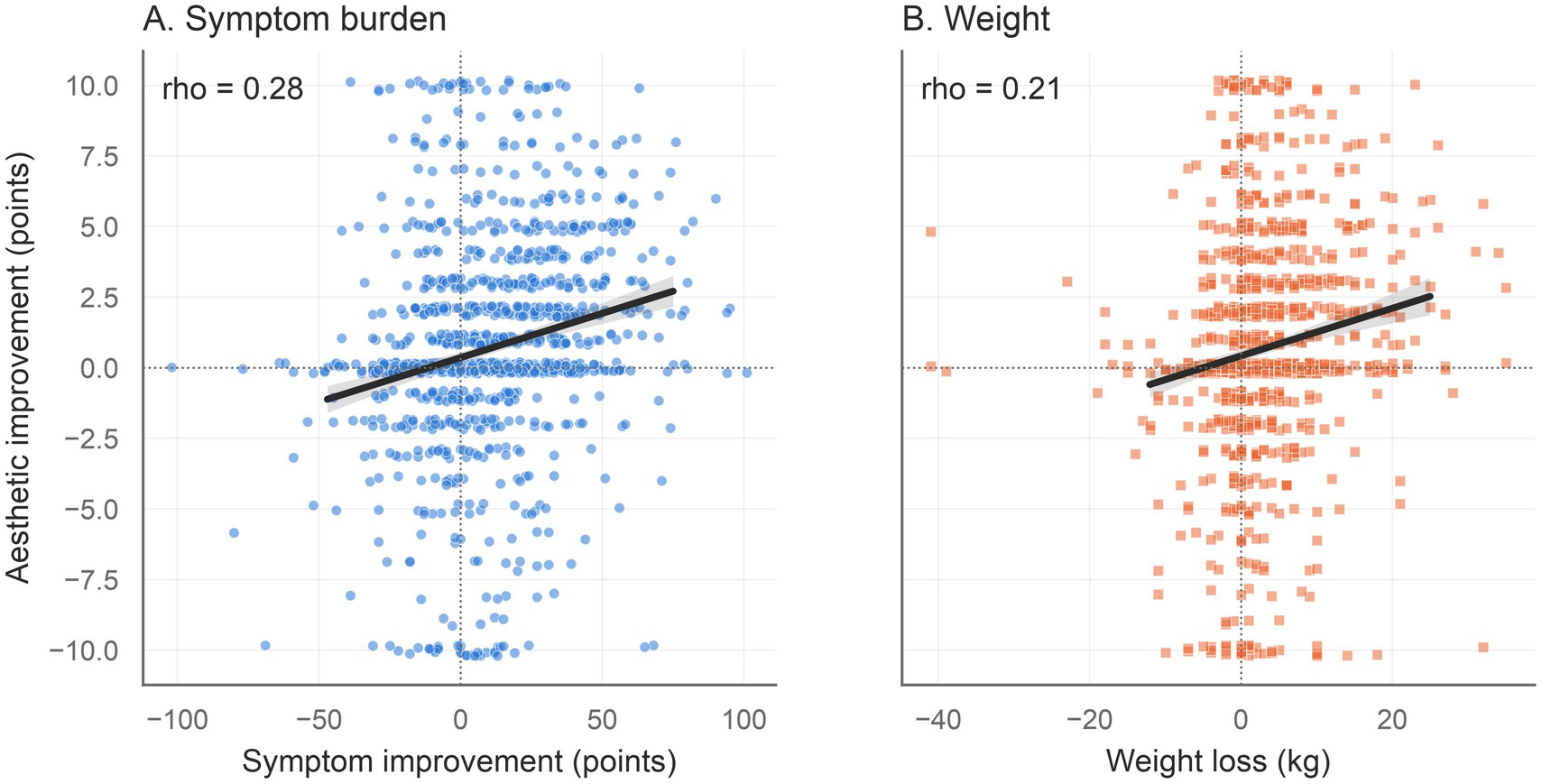
Aesthetic improvement (reduction in aesthetic dissatisfaction) from the first to the last visit plotted against symptom improvement (left) and weight loss (right), in the same 1,297 women, with regression lines and 95% confidence bands. A small vertical jitter (±0.2 points) separates overlapping integer scores.

### Cross-sectional analysis at first visit

Among 3,141 women with complete first-visit data, aesthetic dissatisfaction correlated more strongly with symptom burden (ρ = 0.279) than with body mass index (ρ = 0.171; difference, p < .001); in a model with both and age, the standardized coefficients were 0.22 and 0.06, and 6% of the variance was accounted for. Dissatisfaction was high across the whole range of body size: a score of 9 or 10 was given by 49.5% of women with body mass index below 25 kg/m², 60.6% of those between 25 and 30 kg/m², and 70.2% of those with 30 kg/m² or more.

### Sensitivity and exploratory analyses

The direction of every comparison was the same under all three definitions of change (Figure 3; Supplemental Table S3, part B). With the worst-early to best-late definition, correlations were larger (ρ = 0.380 for symptoms and 0.245 for weight; difference, p < .001). With the second visit as baseline (n = 580), they were 0.301 and 0.224 (p = .11), and the adjusted coefficients were 0.24 and 0.11. Self-reported weight correlated strongly with measured weight (r = 0.95; n = 500), but individual agreement was poor (mean underestimation, 1.4 kg; 95% limits of agreement, −10.5 to +7.7 kg). Symptom burden was higher at the second visit than at the first in 512 of 1,300 women (39.4%), and in 47.4% of women the highest symptom score occurred after the first visit (Supplemental Table S4, part A).

**Figure 3.**
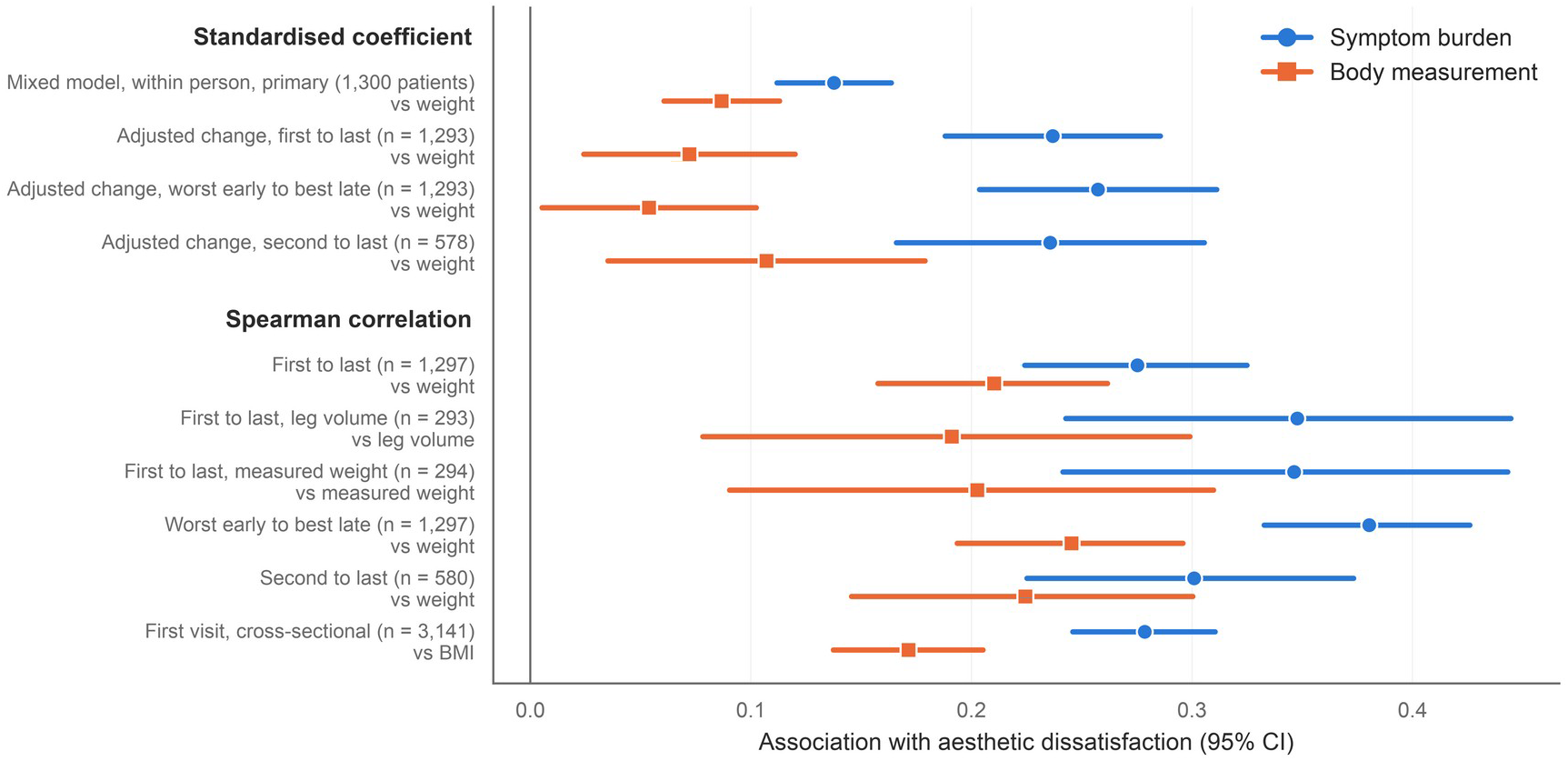
Associations of symptom burden (circles) and of a body measurement (squares) with aesthetic dissatisfaction across the primary, secondary and sensitivity analyses, with 95% confidence intervals. Upper panel: standardized regression coefficients; for the mixed model, the within-person coefficients per standard deviation of each predictor divided by the overall standard deviation of aesthetic dissatisfaction, which is not on exactly the same scale as the change-score coefficients. Lower panel: Spearman correlations between changes (or, for the first visit, between levels), each pair computed in the same women; leg volume and measured weight from bioimpedance within 30 days of the first and last questionnaires.

Eleven of the 13 symptoms correlated with aesthetic change after Bonferroni correction. The strongest were heaviness (ρ = 0.316), fatigue (0.302), sensitivity to touch (0.263), swelling (0.238) and pressure or tension (0.231); pain (0.162) and heat or burning (0.137) were weaker, and cold (0.063) and skin irritation (0.055) were not significant (Supplemental Table S4, part B). The symptom to aesthetic correlation did not differ across age groups (Q = 2.44; p = .30) or body mass index groups (Q = 0.31; p = .86; Supplemental Table S4, part C).

Of the 288 women whose aesthetic dissatisfaction fell by 3 points or more, 74 (25.7%) did not lose weight; their mean weight change was +2.6 kg. Symptom burden improved in 48 of these 74 (64.9%), a proportion similar to that in the remaining women (60.3%; Supplemental Table S4, part D).

## Discussion

In 1,300 women followed for a median of six months, aesthetic dissatisfaction moved with symptom burden more than with weight, body mass index or leg volume. The pattern held within and between women, at first visit in more than 3,000 women, after adjustment, with measured as well as self-reported body size, and under three definitions of change. The associations are moderate, and most of the variance remained unexplained; we read their consistency, however, as support for the interoceptive model.

BDD requires that the perceived defect be absent or slight to others (American Psychiatric Association, 2022). Lipedema limbs are objectively enlarged, so the diagnosis is already strained. Moreover, within women, a typical change in symptoms moved together with a larger change in the aesthetic score than a typical change in weight did, and leg volume, the most direct measure of what women see, was a weaker correlate than symptoms. Dissatisfaction did rise with body mass index between women, but much less than with symptom burden, and it was high across the whole range of body size. We did not assess BDD, and a single questionnaire item can neither establish nor exclude it. What we argue against is the inference, common in clinical practice, that intense dissatisfaction with a lipedema body is by itself evidence of distorted perception.

We offer the interoceptive model as an alternative reading. Heaviness, fatigue, tenderness, swelling and tension were the symptoms most closely tied to aesthetic change, whereas cold and skin irritation were not. Most of these describe how the limb feels from inside: its weight, fullness, tension and sensitivity. Swelling, heaviness and tension are expressions of tissue fluid and edema, and tenderness of tissue sensitization, both described in lipedema together with macrophage infiltration and neurogenic inflammation (Al-Ghadban et al., 2019; Chakraborty et al., 2022; Dinnendahl et al., 2024). Pain and heat, the classic signs of inflammation, tracked aesthetic change less closely, so we describe the link as one with edema and tissue sensitivity.

Fatigue, the second strongest item, is not a limb sensation and may also carry mood. Interoceptive signals contribute to the sense of body ownership and to the affective tone of the body representation (Khalsa et al., 2018; Tsakiris & Critchley, 2016), and a woman whose limb feels swollen and heavy may judge it as large and unattractive in a mirror. In a small longitudinal study, mostly of people with lymphedema, change in body image after drainage correlated with the reduction in limb circumference (Ersoy et al., 2025), so a reduction in size may also contribute; in our data, the change in symptoms contributed more. In this sense, the dissatisfaction is felt rather than seen.

Two practice implications follow, with the caution that our design cannot show cause. First, clinicians who meet a woman’s intense dissatisfaction should carefully assess her symptoms before considering any psychiatric label; mislabeling a symptom-driven complaint as dysmorphic may delay treatment of the disease. Second, clinicians should not assess treatment outcomes in lipedema by weight or volume alone, because a woman may feel and judge her body better without becoming smaller. In this cohort under conservative treatment, symptom reduction went together with aesthetic improvement independently of weight change. If aesthetic satisfaction follows symptoms, conservative treatment directed at symptoms is a direct route to it, and clinicians should judge results by how the body feels, not only by weight lost or volume reduced.

In almost 40% of women the symptom score rose at the second visit. Under-reporting at the first consultation and recalibration of the internal scale (response shift) (Sprangers & Schwartz, 1999) are plausible explanations, as are real fluctuations; our conclusions did not depend on the definition of change.

A social pathway may add to the interoceptive one. In a German series of 511 women, lipedema began at puberty in two thirds, and the diagnosis came on average 16 years after onset (Hamatschek et al., 2022). The doubted symptoms and prescribed weight loss that women described to Melander et al. (2022), and the stigma measured by Falck et al. (2025), are forms of the epistemic injustice described by Carel and Kidd (2014). In fibromyalgia, whose symptoms also lack visible signs, invalidation goes with poorer mental well-being (Kool et al., 2010).

Women whose symptoms health professionals have repeatedly dismissed, often since adolescence, may hold them back, which would fit the rise in symptom scores at the second visit, once women feel that their complaints are heard. Dissatisfaction with the appearance of the legs, by contrast, is a complaint that society readily accepts as legitimate, and one that a large market of aesthetic products and services is built to receive. We hypothesize that, over years of invalidation, women come to voice part of the bodily suffering of lipedema in this accepted language: the complaint migrates from the symptom to the appearance. If so, aesthetic dissatisfaction in lipedema would be, in part, a socially sanctioned way of expressing symptoms that were not believed, which is the opposite of a distorted perception. We could not test this pathway with our data; we offer it as a hypothesis for qualitative and prospective work.

Our findings suggest three recommendations for health policy and professional education, which we offer for discussion in other health systems. Training programs and clinical guidelines for the professionals who first see these women, in primary care, vascular surgery, dermatology, plastic surgery and mental health, should teach that appearance complaints in a symptomatic body call for symptom assessment before a psychiatric diagnosis. Health services and payers that evaluate lipedema care should count symptom relief, and not only weight or volume, as a legitimate outcome. Public and professional communication about lipedema should acknowledge it as a disease that women feel, which may reduce the invalidation that our hypothesized social pathway describes.

### Strengths and limitations

Strengths are the cohort size, the repeated use of one instrument, the within-person design, measured body size, and comparison of all predictors in the same women. Our design was observational and retrospective; associations between changes do not establish that symptom relief causes aesthetic improvement, and we could not resolve the temporal order of the two changes with these visit intervals. Treatment was heterogeneous and not recorded in analyzable form, so we cannot attribute change to any intervention. Follow-up and number of visits varied widely, but neither predicted aesthetic change in the adjusted model. Women reported both symptoms and dissatisfaction on the same questionnaire, so part of their association may reflect common method variance (Podsakoff et al., 2003). Depression and negative affect, which we did not measure, could raise both symptom reports and dissatisfaction; the weak association of the cold and skin items argues against a purely global response style but does not exclude it. We measured aesthetic dissatisfaction with a single item, without a validated body image instrument or psychiatric assessment; most women scored near the top of the scale, and the item’s longitudinal properties have not been formally tested. Self-reported weight agreed poorly with measured weight, which weakens the weight associations; measured weight and leg volume gave the same result in fewer women, who had more visits (mean, 3.9 vs 2.8). Disease stage and comorbidities were not captured in structured form, and findings from a single center that treats many women with severe symptoms may not generalize to other settings.

### Future research

We invite researchers in other countries and disciplines to replicate and extend this work. Prospective studies should include validated body image instruments, interoceptive sensibility, depression, illness invalidation (Kool et al., 2010) and symptoms at fixed intervals, so that researchers can test whether interoceptive measures mediate the relation between symptoms and body image. A structured psychiatric interview would establish how often BDD is actually present in lipedema, and qualitative researchers could explore whether women’s appearance complaints carry experiences of disbelief. Investigators running trials of conservative, symptom-directed treatment should report aesthetic satisfaction and test whether it follows symptom change more closely than volume change.

## Conclusion

In women with lipedema, dissatisfaction with appearance was associated more closely with symptoms, particularly heaviness, fatigue, tenderness, swelling and tension, than with weight or leg volume, within and between women. With this study we intend a theoretical contribution, the model of interoceptive dysmorphia, and a practice contribution: clinicians should assess and treat symptoms in women with lipedema who report intense aesthetic dissatisfaction before attributing it to distorted body perception.

## Declaration of generative AI use

During the preparation of this work the authors used Claude Opus 5.5 (Anthropic) to review the statistical analysis code for errors and to draft and edit English text, because the authors are not native English speakers. The tool did not generate data or results. After using this tool, the authors reviewed and edited the content as needed and take full responsibility for the content of the publication.

## Data availability statement

The de-identified dataset and the analysis code are available from the corresponding author on reasonable request.

## CRediT author statement

**Alexandre Campos Moraes Amato:** Conceptualization, Methodology, Formal analysis, Data curation, Investigation, Writing (original draft), Writing (review and editing). **Juliana Lelis Spirandeli Amato:** Data curation, Validation, Writing (review and editing). **Daniel Augusto Benitti:** Supervision, Writing (review and editing).

## Supplemental material

## Supplemental Methods

### Definitions of change

| Definition | Baseline | Follow-up | Role |
|---|---|---|---|
| First to last | First assessment | Last assessment | Secondary (change-score analyses) |
| Worst early to best late | Highest score in the first half of assessments | Lowest score in the second half | Sensitivity |
| Second to last | Second assessment | Last assessment, at least 14 days later | Sensitivity (participants with at least 3 assessments) |

Weight change always used the first and last recorded weights. The primary analysis (mixed models) uses every assessment and needs no definition of change.

### Mixed models

Aesthetic dissatisfaction at each visit was modeled with fixed effects for the within-person and between-person components of symptom burden (per 10 points) and weight (per 10 kg), years since the first visit and age at the first visit, with a random intercept and a random slope for time per participant (restricted maximum likelihood, statsmodels MixedLM). The within-person component is the visit value minus the participant’s mean; the between-person component is the participant’s mean.

**Supplemental Table S1.** Items of the Lipedema Symptom Assessment Questionnaire (QuASiL)

| Item | Content | Scale |
|---|---|---|
| Q1 | Pain | 0 to 10 |
| Q2 | Sensitivity to touch | 0 to 10 |
| Q3 | Bruising | 0 to 10 |
| Q4 | Pressure or tension | 0 to 10 |
| Q5 | Heat or burning | 0 to 10 |
| Q6 | Cold | 0 to 10 |
| Q7 | Cramps | 0 to 10 |
| Q8 | Heaviness | 0 to 10 |
| Q9 | Fatigue | 0 to 10 |
| Q10 | Swelling | 0 to 10 |
| Q11 | Skin irritation | 0 to 10 |
| Q12 | Itching | 0 to 10 |
| Q13 | Difficulty walking | 0 to 10 |
| Q14 | Impact on quality of life | 0 to 10 |
| Q15 | Are you satisfied with the appearance of your legs? (0 very satisfied, 10 dissatisfied) | 0 to 10 |

0 = absent, 10 = maximum (Q15: 0 = very satisfied, 10 = dissatisfied, analyzed as aesthetic dissatisfaction). Symptom burden = sum of Q1 to Q13 (0 to 130).

**Supplemental Table S2.**
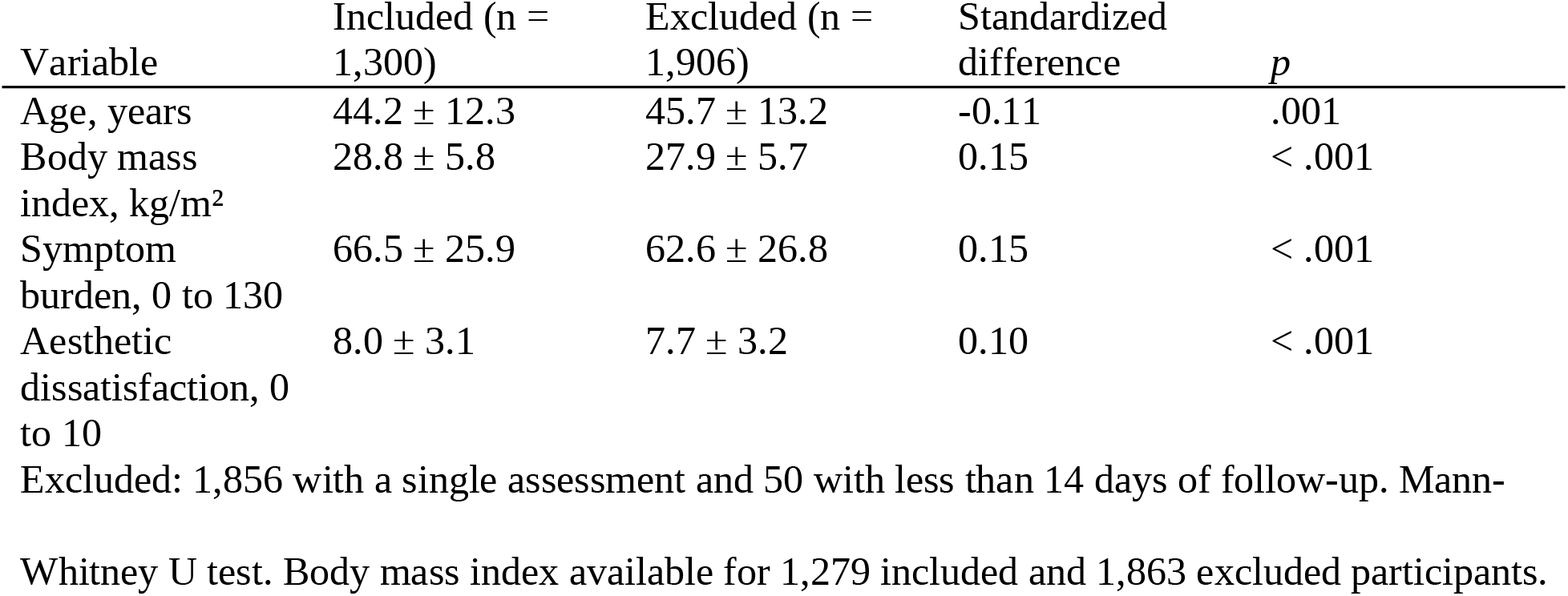
Included and excluded participants at the first visit.

**Supplemental Table S3.** Primary and change-score models.

| **Part A. Linear mixed models of aesthetic dissatisfaction (all visits)** |  |  |  |
| Term | Model 1: symptoms (1,300 women, 4,081 visits) | Model 2: symptoms and weight (1,300 women, 4,069 visits) |  |
|---|---|---|---|
| Symptom burden, within person, per 10 points | 0.351 (0.299 to 0.404) | 0.294 (0.239 to 0.349) |  |
| Symptom burden, between persons, per 10 points | 0.344 (0.292 to 0.395) | 0.334 (0.282 to 0.387) |  |
| Weight, within person, per 10 kg |  | 0.642 (0.448 to 0.837) |  |
| Weight, between persons, per 10 kg |  | 0.100 (0.018 to 0.181) |  |
| Years since first visit | -0.179 (-0.322 to -0.036) | -0.103 (-0.244 to 0.037) |  |
| Age at first visit, per year | 0.017 (0.008 to 0.027) | 0.016 (0.006 to 0.025) |  |
| Random intercept variance | 3.33 | 3.29 |  |
| Random slope (time) variance | 0.60 | 0.52 |  |
| **Part B. Change-score analyses under three definitions of change** |  |  |  |
|  | First to last | Worst early to best late | Second to last |
| Women (with paired weight) | 1,297 | 1,297 | 580 |
| Mean change in symptom burden (SD) | 9.3 (24.7) | 14.3 (25.1) | 6.9 (23.9) |
| Mean change in aesthetic dissatisfaction (SD) | 0.65 (3.58) | 1.42 (3.71) | 0.29 (3.60) |
| ρ, symptom change vs aesthetic change | 0.275 | 0.380 | 0.301 |
| ρ, weight loss vs aesthetic change | 0.210 | 0.245 | 0.224 |
| Difference between correlations, Z (*p*) | 2.09 (.037) | 4.52 (< .001) | 1.60 (.11) |
| Adjusted model, n | 1,293 | 1,293 | 578 |
|  | First to last | Worst early to best late | Second to last |
| Standardized coefficient, symptom change | 0.24 (*p* < .001) | 0.26 (*p* < .001) | 0.24 (*p* < .001) |
| Standardized coefficient, weight loss | 0.07 (*p* = .003) | 0.05 (*p* = .030) | 0.11 (*p* = .004) |
| Model R<sup>2</sup> | 0.42 | 0.40 | 0.48 |

Coefficients in points of aesthetic dissatisfaction (0 to 10), with 95% confidence intervals. Within-person standard deviations: symptom burden 14.3 points, weight 4.1 kg; per standard deviation, the within-person effects in Model 2 are 0.42 points (symptoms) and 0.26 points (weight). All symptom and within-person weight terms *p* < .001.
Difference between dependent correlations by the Meng, Rosenthal and Rubin test. Adjusted models include age, baseline body mass index, baseline symptom and aesthetic scores, log follow-up time and number of visits; most of the explained variance comes from the baseline aesthetic score (regression to the mean). Bioimpedance (first to last): with one assessment within 30 days of the first questionnaire and another within 30 days of the last, ρ was 0.348 for symptom change and 0.191 for leg volume reduction (n = 293; Z = 2.53, *p* = .011), and 0.346 and 0.203 for measured weight loss (n = 294; Z = 2.37, *p* = .018). Stricter linkage (exact full-name match, 421 of the 601 linked participants): 0.388 vs 0.210 for volume (n = 232; *p* = .008) and 0.386 vs 0.225 for measured weight (n = 233; *p* = .014). Without the 30-day window (first and last bioimpedance of each participant): 0.314 vs 0.155 for volume (n = 415; *p* = .004) and 0.321 vs 0.192 for measured weight (n = 423; *p* = .015). Self-reported weight within 30 days of a bioimpedance assessment (n = 500): mean difference −1.38 kg (SD 4.64), 95% limits of agreement −10.5 to +7.7 kg, r = 0.954; difference of 2 kg or less in 66.4%.

**Supplemental Table S4.** Exploratory analyses.

| **Part A. Symptom scores at the first and second visits** |  |  |  |
|  | Women (n = 1,300) |  |  |
|---|---|---|---|
| Symptom burden higher at visit 2 than at visit 1 | 512 (39.4%) |  |  |
| Symptom burden lower at visit 2 | 732 (56.3%) |  |  |
| Symptom burden equal | 56 (4.3%) |  |  |
| Mean change from visit 1 to visit 2 | -6.2 points |  |  |
| Aesthetic dissatisfaction higher at visit 2 | 256 (19.7%) |  |  |
| Highest symptom score after the first visit | 47.4% of participants |  |  |
| Same, participants with at least 3 visits (n = 599) | 53.3% (at visit 2: 23.0%) |  |  |
| **Part B. Item-level correlations with aesthetic change (first to last, n = 1,300)** |  |  |  |
| Item | ρ | Bonferroni *p* |  |
| Heaviness | 0.316 | < .001 |  |
| Fatigue | 0.302 | < .001 |  |
| Sensitivity to touch | 0.263 | < .001 |  |
| Swelling | 0.238 | < .001 |  |
| Pressure or tension | 0.231 | < .001 |  |
| Bruising | 0.186 | < .001 |  |
| Pain | 0.162 | < .001 |  |
| Heat or burning | 0.137 | < .001 |  |
| Itching | 0.133 | < .001 |  |
| Cramps | 0.132 | < .001 |  |
| Difficulty walking | 0.111 | < .001 |  |
| Cold | 0.063 | .31 |  |
| Skin irritation | 0.055 | .62 |  |
| Spearman correlation between change in each item and change in aesthetic dissatisfaction; *p* values multiplied by 13. Exploratory. |  |  |  |
| **Part C. Symptom to aesthetic correlation by age and body mass index (first to last)** |  |  |  |
| Group | n | ρ | *p* |
| Age < 35 years | 274 | 0.320 | < .001 |
| Age 35 to 49 years | 659 | 0.238 | < .001 |
| Age ≥ 50 years | 367 | 0.316 | < .001 |
| Heterogeneity across age groups |  | Q = 2.44 | .30 |
| Body mass index < 25 | 374 | 0.260 | < .001 |
| Body mass index | 461 | 0.268 | < .001 |
| Group | n | ρ | *p* |
| 25 to 29.9 |  |  |  |
| Body mass index ≥ 30 | 461 | 0.293 | < .001 |
| Heterogeneity across body mass index groups |  | Q = 0.31 | .86 |
| Cochran’s Q on Fisher-transformed correlations. Exploratory. |  |  |  |
| **Part D. Aesthetic improvement of 3 points or more without weight loss (first to last)** |  |  |  |
|  | n (%) |  |  |
| Aesthetic improvement ≥ 3 points | 288 of 1,297 (22.2%) |  |  |
| Of these, without weight loss | 74 (25.7%) |  |  |
| Mean weight change in these 74 participants | +2.6 ± 5.5 kg |  |  |
| Symptom improvement in these 74 participants | 48 (64.9%) |  |  |
| Symptom improvement in the remaining participants | 60.3% |  |  |

Exploratory. With the worst-early to best-late definition, all participants in this group had symptom improvement; with first-to-last change that is no longer the case, so this analysis is not used as evidence for the model.

**Supplemental Table S5.**
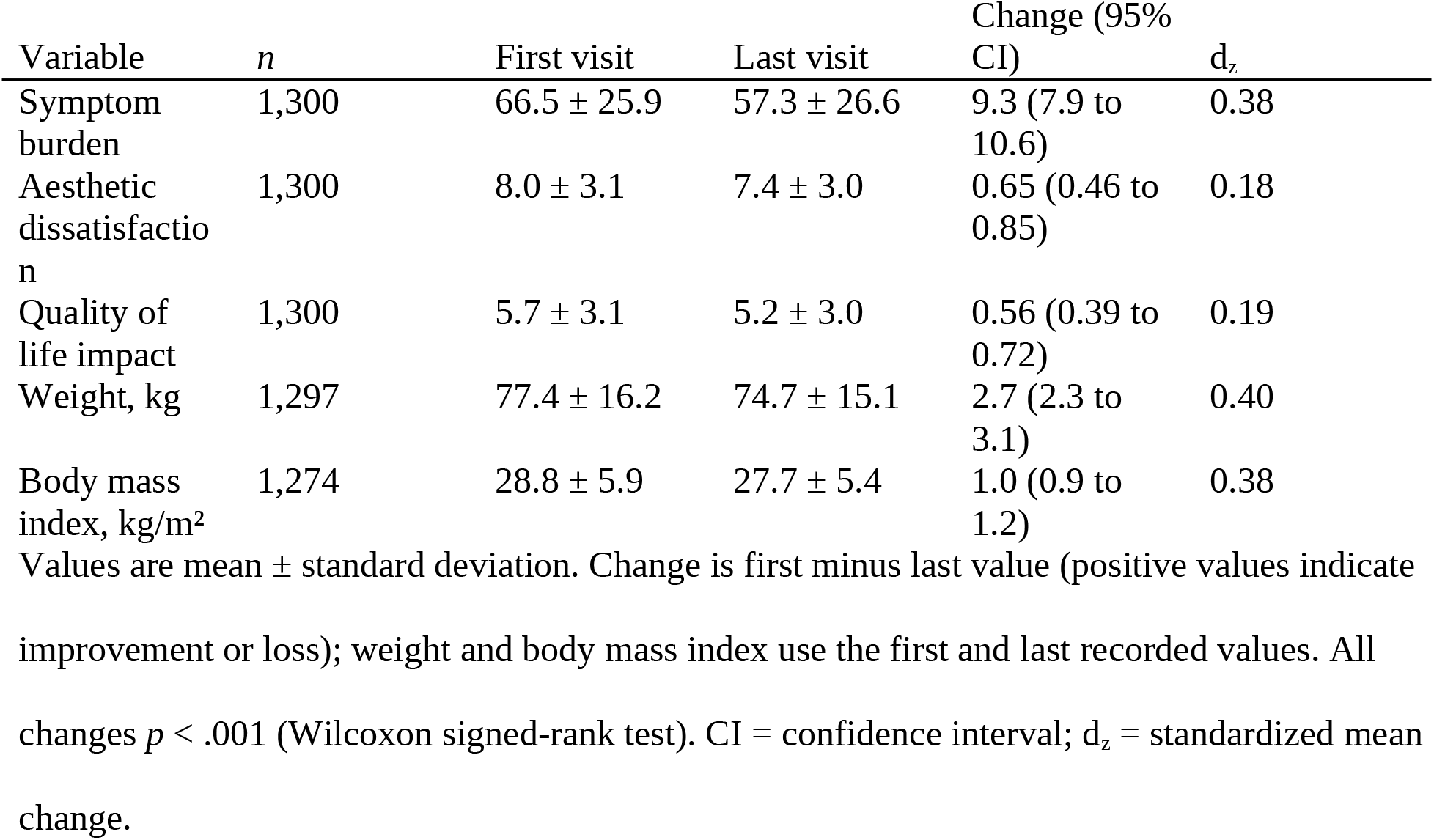
Change from the first to the last visit.

| Variable | *n* | First visit | Last visit | Change (95% CI) | d<sub>z</sub> |
|---|---|---|---|---|---|
| Symptom burden | 1,300 | 66.5 ± 25.9 | 57.3 ± 26.6 | 9.3 (7.9 to 10.6) | 0.38 |
| Aesthetic dissatisfaction | 1,300 | 8.0 ± 3.1 | 7.4 ± 3.0 | 0.65 (0.46 to 0.85) | 0.18 |
| Quality of life impact | 1,300 | 5.7 ± 3.1 | 5.2 ± 3.0 | 0.56 (0.39 to 0.72) | 0.19 |
| Weight, kg | 1,297 | 77.4 ± 16.2 | 74.7 ± 15.1 | 2.7 (2.3 to 3.1) | 0.40 |
| Body mass index, kg/m² | 1,274 | 28.8 ± 5.9 | 27.7 ± 5.4 | 1.0 (0.9 to 1.2) | 0.38 |

Values are mean ± standard deviation. Change is first minus last value (positive values indicate improvement or loss); weight and body mass index use the first and last recorded values. All changes *p* < .001 (Wilcoxon signed-rank test). CI = confidence interval; d<sub>z</sub> = standardized mean change.

